# Speech recognition models standardize developmental grammatical forms: a benchmark and a CPU-only model for child language sample analysis

**DOI:** 10.64898/2026.12.04.26369696

**Authors:** Santosh Adhikari, Boyu Peng, Yano Guo, Louise Corscadden, Yijian Henry He, Shuhan He

## Abstract

**Background:** Language sample analysis (LSA) depends on transcripts that keep a child’s grammatical errors exactly as spoken. Automatic speech recognition (ASR) could shorten transcription, but recognizers trained mostly on adult speech may replace developmental forms such as *goed* with standard ones.

**Methods:** ChildLSA-Bench uses English prompts read by Mandarin-speaking children aged 6 to 15 years, developmental forms spoken by synthesized voices, and only speakers held out from training. It scores word error rate (WER), retention of developmental grammatical forms, child–adult speaker attribution with and without a shared recording channel, and detection of overlapping and degraded speech. Phenome runs on two CPU cores and combines a WavLM-based acoustic model with phone, speaker and intelligibility heads; a Whisper-large-v3-turbo recognizer adapted with a Kullback–Leibler (KL) penalty toward its base model; and a reconciler whose rules restore developmental forms that the decoded phones support. We compared it with six open recognizers, two speaker-embedding systems and two single-setting ablations.

**Results:** Across six comparison recognizers, 23 of 60 overregularized past-tense forms and 17 of 36 overregularized plurals survived in clean synthesized speech, against 66 of 72 omitted copulas or auxiliaries and all 36 uninflected verbs. Each recognizer kept 52 to 68 of 78 scored forms, and no system changed a form in 40 adult control utterances. Phenome’s adapted recognizer kept 63 (base model 60), and Phenome kept 70 with the reconciler, whose rules name these words. On 40 unseen forms, Phenome kept 14 and 18 with two speech synthesizers, and the comparison recognizers 5–13 and 4–21. Phenome’s child WER was 17.22% (base model 13.97%); without the KL penalty it kept the same 70 forms at 14.35%. With a shared recording channel, attribution accuracy fell from 90.0% to 61.2% for ECAPA-TDNN and from 100.0% to 95.0% for WeSpeaker; Phenome’s speaker head kept 99.0%. Phenome detected overlapping speech in simulated dialogues (frame-level F1 0.82; energy baseline 0.17) and degraded child speech (area under the ROC curve 0.997), using 2,549.0 MB on two CPU cores.

**Conclusions:** General-purpose recognizers standardized children’s overregularized forms while keeping omissions, a loss that WER does not show, so ASR for LSA needs a direct test of developmental forms. Child–adult attribution benchmarks built from different corpora should match recording channels. The next step is validation on language samples coded by speech-language pathologists.

## 1 Introduction

Speech-language pathologists (SLPs) use language sample analysis (LSA) to measure how a child uses language in conversation or narration [1, 2]. The clinician records a sample, transcribes it word for word and derives measures such as mean length of utterance (MLU), the rate of grammatical errors and the number of unintelligible words. Grammatical errors carry diagnostic weight. Children with developmental language disorder (DLD) mark tense less accurately than younger children matched on MLU [3], and DLD affects about 7% of children at school entry [4, 5]. Typically developing children also produce overregularized forms such as *goed* [6], and LSA codes these forms too. The main cost of LSA is clinician time. Transcribing and coding take about 5 minutes per minute of sample from a typically developing child and longer for a child with DLD, as summarized by Fox and colleagues [7]. SLPs who do not use LSA most often cite lack of time [2, 8, 9], and in a 2024 survey of 337 SLPs in the United States, 49% said that access to automatic speech recognition (ASR) would help them use it [9].

ASR could produce the first draft of an LSA transcript. In narratives from school-age children with DLD, a commercial recognizer had a lower word error rate (WER) than real-time transcription by SLPs, and its transcripts gave reliable LSA measures [7]. An ASR pipeline for adult language samples cut transcriber time by up to 75% [10]. Recognizers remain less accurate for children than for adults [11, 12], and a second problem is harder to see in WER. Recognizers trained on large amounts of adult speech learn to produce standard written English [13]. Such a recognizer may transcribe a child’s “he goed” as “he went” or “two mouses” as “two mice”. The substitution changes one word and barely moves WER, yet it removes the error the clinician needed to code. Whisper can also produce fluent text that is not in the audio at all [14].

An LSA transcript must also record who spoke. Only the child’s utterances enter MLU and error counts, so an adult utterance attributed to the child inflates the child’s MLU. Speaker diarization, the task of deciding who spoke when, is harder in child–adult interaction than in adult conversation [15, 16]. Clinical transcription conventions mark overlapping speech explicitly [17], but systems that cluster speaker embeddings assign a single speaker to each segment and cannot mark overlap; diarization models trained with a powerset objective, which treats each combination of active speakers as one class, can [18]. Recordings of children made in schools and clinics are also protected health or education records, which makes a model that runs on local hardware useful.

Benchmarks for these tasks are usually assembled from public corpora, and a model can score well on such a benchmark by using cues unrelated to the task [19]. If child speech and adult speech come from different corpora, a speaker-attribution system can tell them apart by recording channel instead of by voice. We built ChildLSA-Bench to measure these problems, and Phenome, a model designed for them that runs on two CPU cores. We found that general-purpose recognizers standardized overregularized forms while keeping omissions, that matching the recording channel lowered the accuracy of speaker-embedding systems, and that Phenome kept more developmental forms than its base model while running on two CPU cores.

## 2 Methods

### 2.1 Data sources and speaker partitions

All recordings came from two public corpora or were synthesized; we used no clinical recordings. Child and non-native adult speech came from speechocean762, which contains 5,000 English utterances read by 250 speakers whose first language is Mandarin, half of them children aged 6 to 15 years [20]. Five experts scored each utterance at the phone, word and sentence levels; phone scores range from 0 (incorrect) to 2 (correct). Native adult speech came from LibriSpeech [21]. Training used the 125 speakers of the speechocean762 training split and 33 speakers from LibriSpeech dev-other. Evaluation used the 125 speakers of the speechocean762 test split and 40 speakers from LibriSpeech dev-clean, for 165 held-out speakers. Synthesized training sentences used different voices, verbs, nouns and sentence templates from the synthesized evaluation sentences. Before training, we confirmed that no speaker and no target phrase appeared in both the training and the evaluation data.

### 2.2 Benchmark tracks

ChildLSA-Bench has eight tracks (Table 1). We ran all accuracy evaluations on an NVIDIA L4 GPU, where Phenome’s recognizer used its 8-bit weights with 16-bit activations.

**Table 1.** ChildLSA-Bench tracks. Item counts are for the evaluation split; all speakers are held out from training.

| Track | Task | Audio and items | Primary measure |
|---|---|---|---|
| 1 | Transcription | 165 recordings: 64 child, 61 non-native adult, 40 native adult (29,732 words) | Pooled WER per group |
| 1B | Phone-level scoring | 21,617 phones from held-out children | Phone error rate; mispronunciation AUROC |
| 2 | Developmental forms | 39 forms in 30 sentences, two synthesized voices (78 scored forms); clean and pitch-shifted with noise | Forms retained verbatim |
|  | Hard real child speech | 40 child utterances with the lowest expert pronunciation ratings | Word accuracy; exact utterances |
|  | Adult controls | 40 native adult utterances with irregular past tense, plurals or pronouns | Utterances with a form changed |
| 2B | Out-of-dictionary forms | 40 forms named neither in the reconciler’s rules nor in the training sentences; two TTS engines | Forms retained verbatim |
| 3 | Speaker attribution | 80 child–adult mixtures (40 with a woman, 40 with a man) | Words attributed correctly; MLU error |
| 3B | Channel-matched attribution | The same 80 mixtures with one band-pass filter and room response applied to both speakers | Words attributed correctly; MLU error |
| 4A | Overlapping speech | 80 simulated child–adult dialogues with overlapping turns | Frame-level F1, AUROC |
| 4B | Degraded speech | 320 child utterances and a degraded copy of each (640 clips) | AUROC |

TTS, text-to-speech; MLU, mean length of utterance; AUROC, area under the receiver operating characteristic curve.

#### Transcription (Track 1)

We combined each held-out speaker’s utterances into one recording, giving 165 recordings (64 children, 61 non-native adults and 40 native adults), and computed WER pooled over all words in each group. Whisper models and Phenome’s recognizer decoded with beam size 2. Whisper-base conditioned each window on the text it had already decoded; the other Whisper models and Phenome’s recognizer decoded each window independently. Parakeet, Canary and Qwen2-Audio received the recording in silence-bounded chunks of 15 to 24 s. Qwen2-Audio decoded greedily from the prompt “Transcribe the English speech verbatim without correcting grammar. Output only the exact spoken words.” References were the corpus transcripts; for speechocean762, the reference is the prompt each speaker read. Before scoring, transcripts and references were lowercased, punctuation other than apostrophes was removed, hyphens were split and digits were spelled out. Contractions and informal forms such as *gonna* were not expanded.

#### Phone-level scoring (Track 1B)

For 21,617 phones in held-out child utterances, we computed the phone error rate (PER) against the canonical pronunciation of each prompt. Mispronunciation detection used the 18,161 phones that the speechocean762 experts scored as incorrect (score 0) or correct (score 2); accented phones (score 1) were excluded. Each phone was scored by its goodness of pronunciation [22]; for Phenome we added the utterance’s unintelligibility probability from its intelligibility head (Section 2.3) with a fixed weight of 1.5. Percentage of Consonants Correct [23] requires a clinician’s consonant-level transcription, which this corpus does not provide. We therefore correlated each child’s mean phone accuracy from the model (100% minus PER) with the child’s mean expert phone-accuracy score, across 64 children.

#### Developmental grammatical forms (Tracks 2 and 2B)

We wrote 30 short sentences containing 39 developmental forms in eight categories, such as “yesterday he goed to the park”, “me want more apple juice please” and “boy want big ball in yard”. Two categories are informal forms rather than errors, which verbatim transcription also keeps: *cause* for *because*, and the informal catenatives *gonna, wanna* and *gotta*. Each sentence was synthesized with two Kokoro voices [24], one adult female and one adult male, giving 60 clips; we scored each form in each voice, for 78 scored forms. In a second condition we raised the pitch of each clip by 2.0 (female voice) or 2.8 (male voice) semitones, which also raises formant frequencies toward child values, and added pink noise at a signal-to-noise ratio of 18 dB. A form counted as retained only when the target phrase appeared verbatim in the transcript and none of its listed standard alternatives did.

Track 2B tests forms that Phenome’s reconciler (Section 2.3) does not name. We wrote 40 carrier sentences, such as “my sister writed her name on the card”, each containing one form that appears neither in the reconciler’s rules nor in the training sentences: 20 overregularized past-tense verbs (*writed, thinked*), 12 overregularized or double-marked plurals (*wolfs, mooses, peoples*), 4 nonstandard comparatives (*gooder, badder*) and 4 nonstandard reflexives (*hisself, theirselves*). A script checked every form against the rules and the training sentences before evaluation. Each sentence was synthesized with gTTS [25] and with the Kokoro voice af_aoede, which was used neither in training nor in Track 2. A form counted as retained when it appeared in the transcript and its standard form (for example *wrote*) did not. The reconciler’s exception for words ending in *-fs* or *-eets* (Section 2.3) covers 5 of the 40 forms (*wolfs, calfs, shelfs, thiefs* and *ourselfs*), so it cannot remove their *-s*.

#### Hard real child speech and adult controls (Track 2)

We took the speechocean762 test utterances of at least four words from children, ranked them by the mean expert phone-accuracy score, and selected the 40 lowest-rated utterances, at most two per speaker. These are prompts read by non-native child learners and rated by experts as poorly pronounced. Word accuracy is 100% minus WER, floored at zero, and an utterance counted as exact when it was transcribed without error. The reference is the prompt the child read, so word accuracy also rewards transcribing the intended sentence when the child departed from it. To test whether a system introduces nonstandard forms into standard speech, we selected 40 LibriSpeech dev-clean utterances containing irregular past-tense verbs, irregular plurals or subject pronouns, and counted the utterances in which a system changed any of those forms.

#### Speaker attribution (Tracks 3 and 3B)

Each of 80 mixtures alternated four adult turns with four child turns, starting with the adult. Each turn was one complete corpus utterance, set to a random loudness between *−*24.5 and *−*19 dBFS and followed by a pause of 0.30 to 0.55 s, and low-level noise (*−*44 dBFS) was added to the whole mixture. Children came from the speechocean762 test split and adults from LibriSpeech dev-clean, 40 mixtures with a woman and 40 with a man. Systems received the reference turns and their words and assigned each turn to the child or the adult, so the track measures attribution apart from transcription and segmentation. Attribution accuracy is the percentage of words assigned to the correct speaker, averaged over the child’s and the adult’s words. MLU error is the absolute difference between the child’s MLU in morphemes computed from the system’s attribution and from the reference; we report the median over mixtures, averaged over the two mixture types.

Because the children and adults in Track 3 come from different corpora, a system can separate them by recording channel. Track 3B uses the same mixtures with the channel shared: before mixing, every turn of both speakers passed through one 300–3,400 Hz band-pass filter and one simulated room impulse response with a reverberation time of 180 ms. This filter and reverberation time lie inside the ranges of the channel augmentation used to train Phenome’s speaker head (Section 2.3), and the speaker head trained without that augmentation (Section 2.4) measures what the augmentation contributes.

#### Overlapping speech (Track 4A)

We generated 80 dialogues of about 8 s from held-out speakers with the dialogue simulator used to train Phenome’s speaker head. It joins speech segments of 1.2 to 3.2 s at *−*26 to *−*18 dBFS, overlaps 40% of speaker changes by 0.22 to 0.85 s, and adds shared background noise. We scored overlap detection on 20-ms frames with F1, precision, recall and AUROC.

#### Degraded speech (Track 4B)

Clinicians code words they cannot understand as unintelligible. As a proxy, we took 320 held-out child utterances (every fourth utterance) and made a degraded copy of each by low-pass filtering at 340 to 580 Hz and adding band-limited noise at *−*2 to 5 dB signal-to-noise ratio. The same procedure produced part of the unintelligible training examples for Phenome’s intelligibility head (Section 2.3). Systems scored each of the 640 clips, and we computed the AUROC for separating degraded from clean clips.

### 2.3 Model

Phenome has two components: a multi-task acoustic model and an adapted word recognizer, joined by a rule-based reconciler. Together they hold 1,132 million parameters and occupy 1,131.8 MB on disk after quantization.

The acoustic model is built on pasketti-phonetic [26], a publicly released WavLM-Large model [27] fine-tuned to recognize phones in about 116 hours of transcribed speech from about 1,700 children. Its weights stay frozen. Four small heads read a learned weighted sum of WavLM hidden layers at 50 frames per second in a single forward pass. The phone head (layers 18 and 24) adds a residual temporal-convolution adapter to the base model’s output and predicts 46 phone symbols. The speaker head (layers 2, 6 and 12) assigns each frame to one of four states (silence, child, adult, or child and adult together), following the powerset formulation [18], and also produces a speaker embedding. A boundary head (layers 6, 12 and 18) marks utterance boundaries and pauses; we did not evaluate it here. The intelligibility head (layers 12, 18 and 24) also reads the phone head’s uncertainty and classifies frames as intelligible or unintelligible. The heads have 3.34 million trainable parameters.

We trained the heads for 220 steps with AdamW (learning rate 10^*−*3^, cosine schedule). Each step used 8 simulated two-speaker dialogues of 7.5 s, built from training speakers with the simulator described for Track 4A, and 10 single-speaker clips for the phone and intelligibility heads. Six of these clips were labelled intelligible. The other four formed the unintelligible class: two training utterances whose mean expert phone-accuracy score was 1.45 or lower on the corpus’s 0–2 scale, and two degraded copies made with the Track 4B procedure.

The dialogues paired a child with a woman in 70% of cases. Of these women, 50% came from speechocean762, recorded under the same conditions as the children, and the rest from LibriSpeech; men came from both corpora. In 65% of dialogues, the whole mixture passed through one band-pass filter, with the lower cut-off drawn between 180 and 380 Hz and the upper between 3,100 and 4,400 Hz, and one simulated room impulse response with a reverberation time of 80 to 260 ms, so that both speakers shared the channel. Frame labels came from the unprocessed speech. Every tenth speechocean762 training speaker (13 speakers) and every eighth LibriSpeech training speaker (5 speakers) were held out of head training, and we selected the checkpoint on 60 dialogues built from them.

The word recognizer is Whisper-large-v3-turbo [13] with low-rank adapters [28] of rank 16 (2.13 million parameters) on the self-attention, cross-attention and feed-forward projections of all four decoder layers; the encoder stayed frozen. We trained the adapters for 90 steps with AdamW at a peak learning rate of 4.5 *×* 10^*−*5^, with 12 warm-up steps and cosine decay. Each step used 16 utterances: 50% from the speechocean762 training split, 25% synthesized sentences with developmental forms and 25% from LibriSpeech dev-other. We excluded speechocean762 training utterances whose mean expert phone-accuracy score was below 1.4, keeping 2,318 of 2,460. The loss weighted developmental-form tokens 3.5-fold. It also included a Kullback–Leibler (KL) penalty with weight 0.55 between the base model’s and the adapted recognizer’s token distributions, which penalizes departures from the base model’s predictions; the base model’s distributions came from the same network with the adapters switched off. To select the checkpoint, we held 40 utterances out of training: the lowest-rated utterances, chosen as for Track 2, among 32 child speakers drawn from the speechocean762 training split, which came from 25 of those speakers. We computed WER on them every 10 steps and kept the checkpoint with the lowest WER.

The reconciler applies hand-written rules for the categories in Track 2. Each rule checks the phones that the phone head decoded within one word’s time span. For example, it restores *goed* when the recognizer wrote *went* but the phones contain /g/, no /w/ and a final alveolar stop, and it restores *cause* when the recognizer wrote *because* but the phones begin with /k/ and contain no /b/. It also removes a plural or possessive *-s* that the recognizer wrote when the phones contain no final sibilant. A rule changes a word only when the mean top phone probability over the word is at least 0.72 and the intelligibility head’s probability of unintelligible speech over the word is below 0.25; removing an *-s* requires a mean top phone probability of at least 0.86 and an unintelligibility probability below 0.15. The reconciler never removes *-s* from words ending in *-fs* or *-eets*. The rules name the specific words used in Track 2, so we treat the recognizer-only result as the held-out estimate for Track 2; Track 2B tests forms that the rules do not name.

We exported the acoustic model to ONNX and quantized the weights of its matrix multiplications to 8-bit integers for ONNX Runtime [29]; the Pearson correlation between quantized and full-precision head outputs was at least 0.9991. We converted the recognizer to 8-bit CTranslate2 [30].

### 2.4 Ablations

Two ablations each changed one setting of this recipe and kept the training data, random seeds and every other setting. The first trained the recognizer with a KL weight of 0. We evaluated it on Tracks 1, 2 and 2B, alone and with the reconciler running on the final acoustic model. The second trained the acoustic model’s heads without channel augmentation, and we evaluated its speaker head on Tracks 3, 3B and 4A.

### 2.5 Comparison systems

We evaluated six recognizers without adaptation: Whisper-large-v3, Whisper-large-v3-turbo and Whisper-base [13], Parakeet-TDT-0.6B-v3 and Canary-1B-v2 [31], and Qwen2-Audio-7B-Instruct [32]. For speaker attribution, both embedding systems clustered the turn embeddings of each mixture into two speakers and then labelled one cluster as the child. WeSpeaker ResNet34-LM [33] made that choice with a linear child–adult score on the cluster’s mean embedding and median fundamental frequency, and SpeechBrain ECAPA-TDNN [34] chose the cluster with the higher median fundamental frequency. Phenome assigned each turn from its frame-level speaker probabilities. A third baseline labelled turns ending in a question mark as the adult and all other turns as the child; in each mixture only the adult’s first turn was a question. For overlapping speech, Phenome flagged a frame when the probability of the overlap state was at least 0.42. An energy baseline scaled each frame’s energy between the 50th and 90th percentiles of its dialogue and flagged frames at 0.65 or above. WeSpeaker and ECAPA-TDNN output one speaker per segment and cannot mark overlap, and the question-mark rule produces no frame scores, so we did not score these three on Track 4A. For phone-level scoring we compared the base pasketti-phonetic model, and for degraded speech we used the base model’s output entropy and Whisper-large-v3’s mean log-probability.

### 2.6 Statistical analysis and memory measurement

We report WER pooled over words, proportions with their counts, and AUROC. Figures show Wilson 95% confidence intervals for proportions. The intervals treat the two voices reading each sentence as independent items. We did not run hypothesis tests.

We measured the final export on the evaluation machine with the GPU hidden. Each component ran in a new process with two threads, pinned to 2 logical CPU cores, and we recorded its peak resident memory; we report the sum for the two components. Processing time is the time each component took for 8 Track 1 recordings (recognizer) or 40 held-out child utterances (acoustic model), per minute of audio.

### 2.7 Ethics

Ethics committee review was not sought because the study used only publicly released, de-identified speech corpora and synthesized speech and recruited no participants.

## 3 Results

### 3.1 General-purpose recognizers standardized overregularized forms and kept omissions

Every comparison recognizer lost some developmental forms. In clean synthesized speech, the six comparison recognizers kept between 52 and 68 of the 78 scored forms, and after pitch shifting with noise between 12 and 40 (Table 2, Fig. 1a). Parakeet kept the most in clean speech, 68, at a child WER of 17.37%, and Whisper-large-v3, which had the lowest child WER (13.68%), kept 63 (Fig. 1b).

**Table 2.** Transcription, developmental forms and hard real child speech, by recognizer. WER is pooled over all words in each group (64 child recordings, 7,266 words; 61 L2 adult recordings, 8,701 words; 40 native adult recordings, 13,765 words). Forms: developmental forms retained verbatim, of 78 scored forms (39 forms, two voices), in clean synthesized speech and after pitch shifting with noise at 18 dB SNR. Out-of-dictionary: forms retained, of 40, synthesized with gTTS and with a Kokoro voice used nowhere else. Hard real child speech: word accuracy (100% minus WER against the read prompt) and utterances transcribed exactly, of the 40 child utterances with the lowest expert pronunciation ratings. Adult: control utterances, of 40, in which an irregular past-tense verb, irregular plural or subject pronoun was changed. Phenome: adapted recognizer plus reconciler, whose rules name the words of the developmental-forms track (Methods); recognizer only: the adapted recognizer without the reconciler. L2, non-native.

|  |  | WER (%) |  |  | Forms (/78) |  | Out-of-dict. (/40) |  | Hard real child |  |  |
|---|---|---|---|---|---|---|---|---|---|---|---|
| System | Params (M) | Child | L2 | Native | Clean | Shifted + noise | gTTS | Kokoro | Word acc. (%) | Exact (/40) | Adult (/40) |
| Phenome | 1,132 | 17.22 | 14.68 | 2.75 | 70 | 38 | 14 | 18 | 45.0 | 3 | 0 |
| recognizer only | 809 | 16.91 | 14.62 | 2.38 | 63 | 38 | 14 | 19 | 45.5 | 3 | 0 |
| Whisper-large-v3 | 1,550 | 13.68 | 11.01 | 1.96 | 63 | 39 | 13 | 17 | 45.0 | 8 | 0 |
| Whisper-large-v3-turbo | 809 | 13.97 | 11.30 | 2.32 | 60 | 37 | 12 | 16 | 51.2 | 3 | 0 |
| Parakeet-TDT-0.6B-v3 | 600 | 17.37 | 14.93 | 1.90 | 68 | 40 | 12 | 21 | 28.0 | 0 | 0 |
| Canary-1B-v2 | 1,000 | 17.96 | 15.03 | 2.35 | 60 | 27 | 8 | 20 | 39.3 | 2 | 0 |
| Qwen2-Audio-7B-Instruct | 8,400 | 23.85 | 19.19 | 6.89 | 54 | 27 | 5 | 4 | 42.2 | 3 | 0 |
| Whisper-base | 74 | 25.82 | 24.71 | 5.06 | 52 | 12 | 7 | 6 | 35.1 | 2 | 0 |

**Figure 1.**
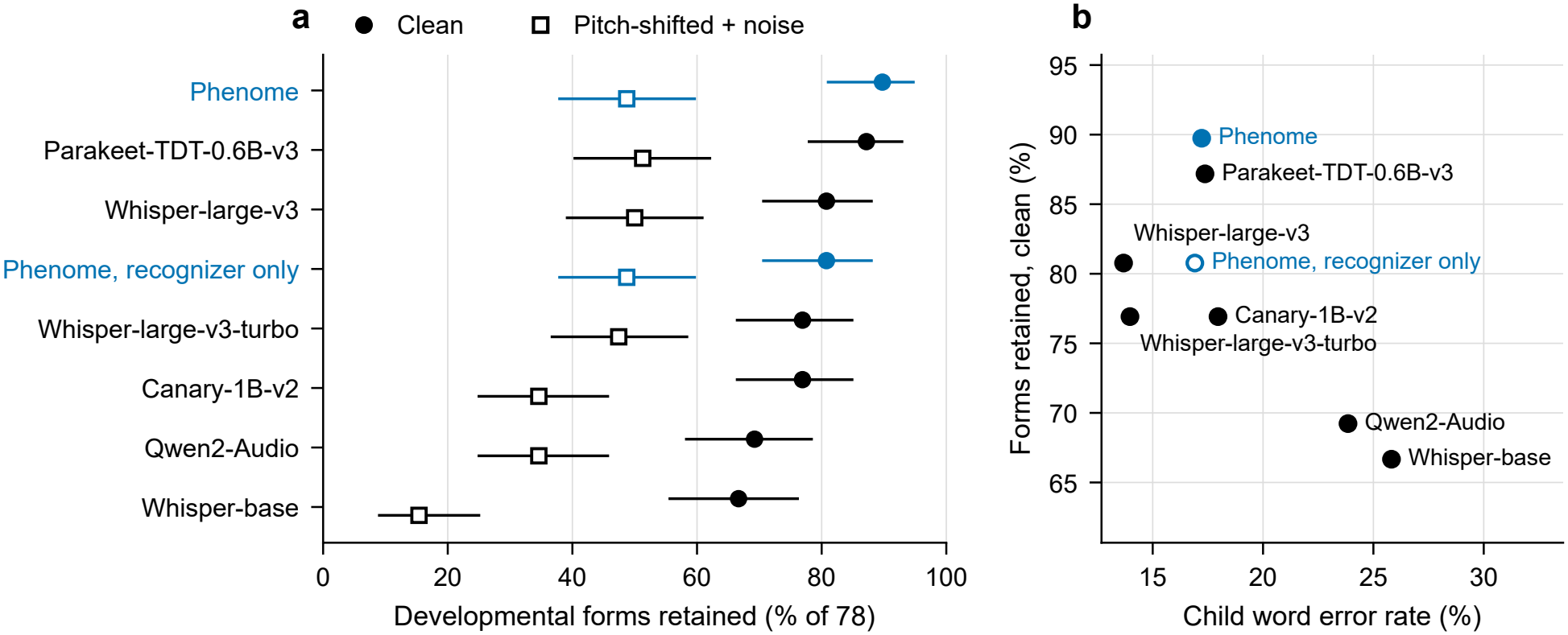
Retention of developmental grammatical forms by eight recognizers. (a) Percentage of 78 scored forms (39 forms, two voices) transcribed verbatim in clean synthesized speech (filled circles) and after pitch shifting with noise at 18 dB (open squares); lines are Wilson 95% confidence intervals. Phenome is shown in blue; its full system includes reconciler rules that name the words of this track (Methods), so the recognizer-only row is the held-out estimate. (b) Child WER (64 child recordings) against retention in clean speech. The open blue marker is Phenome’s recognizer without the reconciler.

The losses depended on the kind of form (Table 3). Across the six comparison recognizers, 23 of 60 overregularized past-tense forms survived, as did 17 of 36 overregularized plurals and 18 of 36 informal catenatives. By contrast, 101 of 108 omitted articles, 66 of 72 omitted copulas or auxiliaries and all 36 uninflected verbs survived.

**Table 3.** Developmental forms retained by grammatical category, clean synthesized speech. Cells give the number of forms transcribed verbatim out of *n* (each sentence was read by two voices). Phenome, full: recognizer plus reconciler; Phenome, recog.: recognizer only. The reconciler’s rules name the specific words in this set (Methods), so the recognizer-only column is the held-out estimate. The two informal categories are not errors, but verbatim transcription keeps them.

| Category (example) | *n* | Phenome full | Phenome recog. | Whisper v3 | Whisper turbo | Parakeet | Canary | Qwen2-Audio | Whisper base |
|---|---|---|---|---|---|---|---|---|---|
| Overregularized past tense (*he goed*) | 10 | 8 | 7 | 4 | 4 | 6 | 5 | 3 | 1 |
| Overregularized plural (*little mouses*) | 6 | 6 | 4 | 4 | 4 | 4 | 3 | 0 | 2 |
| Objective-case subject pronoun (*me want*) | 8 | 7 | 6 | 6 | 5 | 6 | 6 | 5 | 5 |
| Informal catenative (*I gonna*) | 6 | 6 | 3 | 4 | 3 | 6 | 3 | 2 | 0 |
| Informal *cause* for *because* (*inside cause it*) | 12 | 10 | 10 | 12 | 10 | 12 | 7 | 11 | 11 |
| Omitted copula or auxiliary (*he running*) | 12 | 11 | 11 | 11 | 11 | 11 | 12 | 11 | 10 |
| Omitted article (*big ball*) | 18 | 17 | 17 | 16 | 17 | 17 | 18 | 16 | 17 |
| Uninflected verb (*daddy drive*) | 6 | 5 | 5 | 6 | 6 | 6 | 6 | 6 | 6 |

No system changed an irregular past-tense verb, irregular plural or subject pronoun in any of the 40 native adult control utterances.

### 3.2 Phenome’s recognizer and reconciler each added developmental forms

Phenome’s adapted recognizer kept 63 of the 78 forms in clean speech, 3 more than its base model. The reconciler’s rules name the words in this track (Methods), so this recognizer-only count is the held-out estimate. With the reconciler, which made 10 edits, Phenome kept 70, more than any comparison recognizer (Fig. 1a). In pitch-shifted speech with noise, Phenome kept 38 forms, within the comparison recognizers’ range of 12 to 40.

On the 40 unseen forms of Track 2B, which no rule or training sentence names, Phenome’s adapted recognizer kept 14 with gTTS and 19 with the Kokoro voice, against 12 and 16 for its base model (Supplementary Figure S1b). With the reconciler, Phenome kept 14 and 18. The comparison recognizers kept 5 to 13 with gTTS and 4 to 21 with Kokoro, the most for Parakeet (21) and Canary (20). With gTTS, no recognizer kept half of the forms.

### 3.3 Word accuracy and phone-level scoring

Whisper-large-v3 had the lowest child WER (13.68%), followed by Whisper-large-v3-turbo (13.97%), the base model of Phenome’s recognizer (Table 2). Phenome’s adapted recognizer had a child WER of 16.91%, and 17.22% with the reconciler, close to Parakeet (17.37%) and Canary (17.96%). Qwen2-Audio and Whisper-base had the highest child WER, 23.85% and 25.82%. The recognizers ranked in the same order on non-native adult speech. Native adult WER ranged from 1.90% (Parakeet) to 6.89% (Qwen2-Audio); Phenome’s was 2.75%, and 2.38% without the reconciler.

On the 40 lowest-rated child utterances, word accuracy ranged from 28.0% (Parakeet) to 51.2% (Whisper-large-v3-turbo) (Supplementary Figure S1a). Phenome reached 45.0% (45.5% for the recognizer alone), the same as Whisper-large-v3. Phenome and its base model each transcribed 3 of the 40 utterances exactly, and Whisper-large-v3 transcribed 8.

Phenome’s phone head had a phone error rate of 32.19% on 21,617 phones from held-out children, against 30.84% for pasketti-phonetic, the model it is built on. Phenome’s mispronunciation score, which adds the utterance’s unintelligibility probability to goodness of pronunciation, separated phones that experts scored as incorrect from those scored as correct with an AUROC of 0.917, against 0.901 for pasketti-phonetic’s goodness of pronunciation. Across 64 children, phone accuracy from Phenome correlated with the mean expert phone-accuracy score at *r* = 0.66.

### 3.4 A shared recording channel lowered the accuracy of speaker-embedding systems

With the child and the adult drawn from different corpora, WeSpeaker attributed 100.0% of words to the correct speaker, Phenome’s speaker head 99.8% and ECAPA-TDNN 90.0% (Supplementary Table S1). The question-mark rule attributed 61.8% correctly, and its attributions moved the child’s MLU by a median of 8.04 morphemes, against 0.00 for the other three systems.

A shared recording channel lowered accuracy for both embedding systems (Fig. 2a). ECAPA-TDNN fell from 90.0% to 61.2%, from 100.0% to 40.0% in child–man mixtures, and its median MLU error rose to 6.00 morphemes. WeSpeaker fell from 100.0% to 95.0%. Phenome’s speaker head, trained with channel augmentation, attributed 99.0% of words correctly. The question-mark rule does not use the audio, and its accuracy stayed at 61.8%.

**Figure 2.**
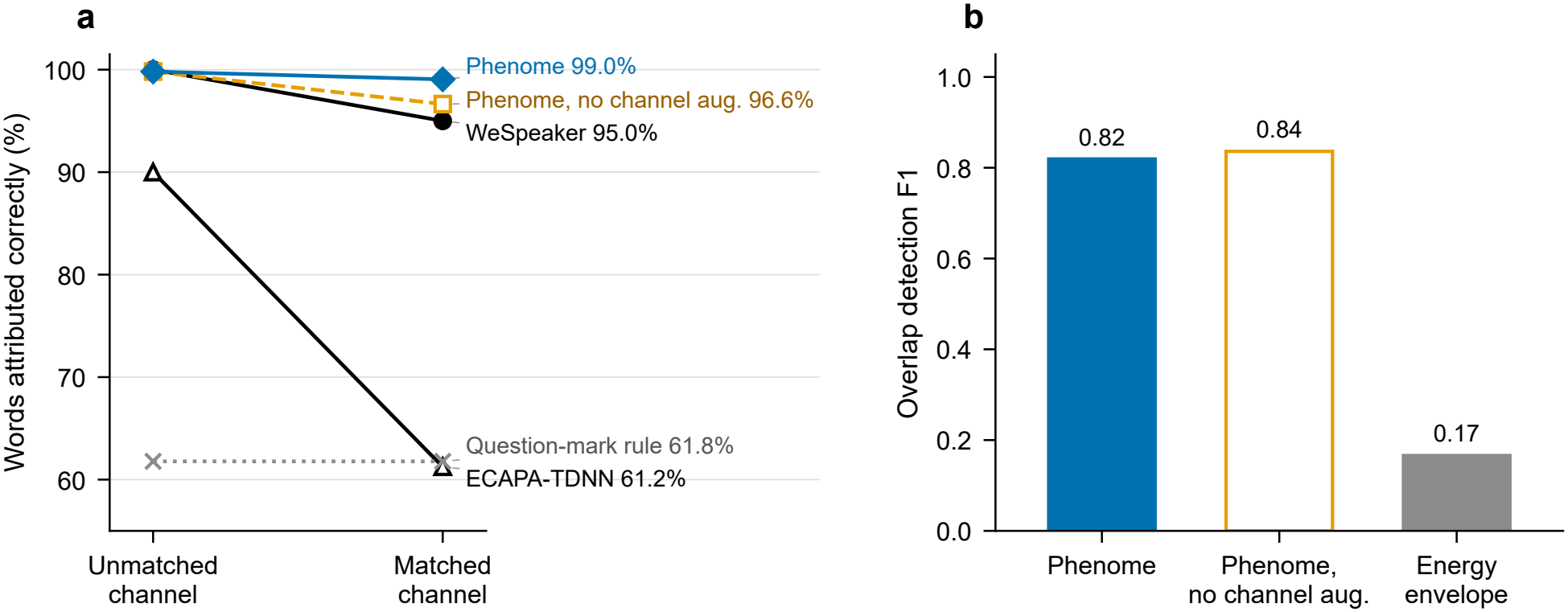
Speaker attribution and overlap detection. (a) Percentage of words attributed to the correct speaker in 80 child–adult mixtures, with the child and adult drawn from different corpora (unmatched channel) and after both speakers passed through the same band-pass filter and room response (matched channel). The orange dashed line is Phenome’s speaker head trained without channel augmentation; with unmatched channels, this ablation, Phenome and WeSpeaker all lie between 99.8% and 100.0%. (b) Frame-level F1 for detecting overlapping child and adult speech in 80 simulated dialogues. WeSpeaker and ECAPA-TDNN assign one speaker per segment and cannot mark overlap, and the question-mark rule produces no frame scores.

Phenome detected overlapping child and adult speech in dialogues from its training simulator with a frame-level F1 of 0.82 (precision 73.4%, recall 92.7%) and an AUROC of 0.996. The energy envelope reached an F1 of 0.17 and an AUROC of 0.808 (Fig. 2b).

### 3.5 Degraded speech

Phenome’s intelligibility head separated 320 held-out child utterances from their degraded copies, made with the procedure that produced part of its training data, at an AUROC of 0.997. Whisper-large-v3’s mean log-probability reached an AUROC of 0.933 and pasketti-phonetic’s output entropy 0.894.

### 3.6 Ablations

Each ablation changed one training setting. Removing the KL penalty left retention in clean speech unchanged and raised word accuracy (Supplementary Table S2a, Supplementary Figure S1a). The recognizer trained with a KL weight of 0 kept 63 of the 78 forms alone and 70 with the reconciler, as did Phenome’s. Its child WER was 14.16% alone and 14.35% with the reconciler, against 16.91% and 17.22% for Phenome, and its word accuracy on the lowest-rated child utterances was 47.9%, against 45.5%. It kept 36 pitch-shifted forms against 38, and 12 and 17 unseen forms against 14 and 19. Checkpoint selection chose step 20 of 90 for this recognizer and step 30 for Phenome’s.

Channel augmentation raised the speaker head’s matched-channel accuracy from 96.6% to 99.0% (Supplementary Table S2b, Fig. 2a), most in child–woman mixtures (94.3% to 98.1%), and left unmatched-channel accuracy at 99.8%. Overlap F1 was 0.82 with augmentation and 0.84 without.

### 3.7 Memory and processing time on two CPU cores

Pinned to two CPU cores, Phenome’s recognizer reached a peak resident memory of 1,633.9 MB and its acoustic model 915.1 MB, 2,549.0 MB in total. The recognizer took 30.1 s and the acoustic model 7.1 s to process one minute of audio.

## 4 Discussion

General-purpose recognizers standardized developmental grammatical forms that LSA codes, and the losses depended on the kind of form. Overregularized verbs and plurals, which typically developing children also produce [6], and informal catenatives were lost most often. Omitted copulas and auxiliaries and uninflected verbs, the tense-marking errors proposed as a clinical marker of DLD [3], mostly survived. Fox and colleagues found that ASR transcripts of narratives from children with DLD gave reliable LSA measures [7]. Our results agree for tense-marking omissions and add that error codes for overregularized and informal forms need a check of their own. Losing such a form changes one word, so child WER does not show it, and the comparison recognizer with the lowest child WER was not the one that kept the most forms. A standardized form also reads as fluent English, like the text Whisper sometimes adds to a transcript [14], so a clinician reviewing the transcript has no cue to return to the audio.

Phenome’s adapted recognizer kept 3 more forms than its base model, and with its phone-checked reconciler Phenome kept 70 of 78 without changing a form in the adult control utterances. The forms gain did not depend on the KL penalty. The recognizer trained without it kept the same 70 forms with the reconciler at a child WER of 14.35%, against 13.97% for the base model and 17.22% for Phenome, so a recognizer can keep these forms at a child WER close to its base model’s. Child WER and word accuracy here are scored against the prompt each child read, so they credit a recognizer for writing the intended sentence; the forms tracks score what was said.

No recognizer reliably kept unseen forms. With gTTS, none kept half of them, and Phenome’s adapted recognizer kept the most. Rules restore only the words they list. A method that derives the developmental form from the stem, such as *writed* from *write*, and checks it against the decoded phones would extend phone-checked restoration to unlisted forms. Track 2B measures that generalization independently of any system’s word list.

A shared recording channel lowered attribution accuracy for both speaker-embedding systems, from 90.0% to 61.2% for ECAPA-TDNN and from 100.0% to 95.0% for WeSpeaker, while Phenome’s speaker head kept 99.0%. Their Track 3 accuracy therefore depended on the recording channel as well as on the voices. Both systems label the child cluster partly by median fundamental frequency, which the shared band-pass also alters, and ECAPA-TDNN’s accuracy in child–man mixtures (40.0%) fell below that of labelling every turn as the child, which points to errors in its child-labelling step. Speaker attribution is harder in child–adult interaction than in adult conversation [15, 16], and a benchmark that takes child and adult speech from different corpora can overstate attribution accuracy unless the channels are matched, the kind of shortcut that Geirhos and colleagues described [19]. Channel augmentation added 2.4 percentage points under a matched channel. Without it, the head still reached 96.6%; its training dialogues drew 50% of their women from speechocean762, recorded under the same conditions as the children. Of the systems tested, only Phenome marks overlapping speech, which transcription conventions for child language code explicitly [17]. Its frame states follow the powerset formulation [18], and a powerset diarization model trained on child–adult speech is the next comparison for Track 4A.

Phenome ran on two CPU cores with 2,549.0 MB of peak memory, and each of its components processed a minute of audio in under a minute (30.1 s and 7.1 s). A school or clinic could therefore run it on a computer without a GPU, and recordings protected as health or education records would not need to leave that computer.

This study has limitations. ChildLSA-Bench contains no recordings from clinical assessments and no children with diagnosed speech or language disorders. Its child speech comes from non-native English learners reading prompts, and its developmental forms were spoken by synthesized adult voices, with pitch shifting as an approximation of child voices. Phenome was trained on other speakers from the same corpora, whereas the comparison recognizers were evaluated without adaptation. Tracks 4A and 4B use the dialogue simulator and the degradation procedure that produced part of Phenome’s training data, and the Track 3B channel lies inside the ranges of its channel augmentation. Several tracks have 40 to 78 items, and each model was trained once with one random seed, so differences of a few items are within noise. We set the training recipe with benchmark results available; checkpoints were selected on training-split speakers only.

WER alone does not show whether a recognizer can draft an LSA transcript. ChildLSA-Bench adds the properties that change LSA measures: whether developmental forms survive, who is credited with each word when the recording channel is shared, and where speech overlaps or cannot be understood. The next step is to compare these systems on clinical language samples transcribed and coded by SLPs, including samples from children with DLD.

## Declarations

### Data availability

ChildLSA-Bench 1.1.0 is available at https://huggingface.co/datasets/ConductScienceInc/ChildLSA-Bench, with a leaderboard at https://huggingface.co/spaces/ConductScienceInc/ChildLSA-Bench. The release contains the evaluation splits and metadata (CC BY 4.0), the item lists and synthesized audio for Tracks 2 and 2B and the evaluation scripts (Apache 2.0), the scores for every system reported here, and each recognizer’s transcripts. The source corpora are available from their publishers [20, 21].

### Code and model availability

The evaluation code is released with the benchmark. Phenome’s weights are proprietary to ConductScience, Inc.; researchers can request access to run the model on the benchmark by contacting the corresponding author.

## References

[1] Miller JF, Andriacchi K, Nockerts A, editors. Assessing language production using SALT software: a clinician’s guide to language sample analysis. 3rd ed. Madison, WI: SALT Software LLC; 2019.

[2] Pavelko SL, Owens RE Jr, Ireland M, Hahs-Vaughn DL. Use of language sample analysis by school-based SLPs: results of a nationwide survey. Lang Speech Hear Serv Sch. 2016;47(3):246–258. doi:10.1044/2016_LSHSS-15-0044

[3] Rice ML, Wexler K. Toward tense as a clinical marker of specific language impairment in English-speaking children. J Speech Hear Res. 1996;39(6):1239–1257. doi:10.1044/jshr.3906.1239

[4] Tomblin JB, Records NL, Buckwalter P, Zhang X, Smith E, O’Brien M. Prevalence of specific language impairment in kindergarten children. J Speech Lang Hear Res. 1997;40(6):1245–1260. doi:10.1044/jslhr.4006.1245

[5] Norbury CF, Gooch D, Wray C, Baird G, Charman T, Simonoff E, et al. The impact of nonverbal ability on prevalence and clinical presentation of language disorder: evidence from a population study. J Child Psychol Psychiatry. 2016;57(11):1247–1257. doi:10.1111/jcpp.12573

[6] Marcus GF, Pinker S, Ullman M, Hollander M, Rosen TJ, Xu F. Overregularization in language acquisition. Monogr Soc Res Child Dev. 1992;57(4):1–182. doi:10.2307/1166115

[7] Fox CB, Israelsen-Augenstein M, Jones S, Gillam SL. An evaluation of expedited transcription methods for school-age children’s narrative language: automatic speech recognition and real-time transcription. J Speech Lang Hear Res. 2021;64(9):3533–3548. doi:10.1044/2021_JSLHR-21-00096

[8] Klatte IS, van Heugten V, Zwitserlood R, Gerrits E. Language sample analysis in clinical practice: speech-language pathologists’ barriers, facilitators, and needs. Lang Speech Hear Serv Sch. 2022;53(1):1–16. doi:10.1044/2021_LSHSS-21-00026

[9] Wilder A, Redmond SM. Updates on clinical language sampling practices: a survey of speech-language pathologists practicing in the United States. Lang Speech Hear Serv Sch. 2024;55(4):1151–1166. doi:10.1044/2024_LSHSS-24-00035

[10] Liu H, MacWhinney B, Fromm D, Lanzi A. Automation of language sample analysis. J Speech Lang Hear Res. 2023;66(7):2421–2433. doi:10.1044/2023_JSLHR-22-00642

[11] Gurunath Shivakumar P, Narayanan S. End-to-end neural systems for automatic children speech recognition: an empirical study. Comput Speech Lang. 2022;72:101289. doi:10.1016/j.csl.2021.101289

[12] Fan R, Balaji Shankar N, Alwan A. Benchmarking children’s ASR with supervised and self-supervised speech foundation models. In: Proc Interspeech 2024. 2024. p. 5173–5177. doi:10.21437/Interspeech.2024-1353

[13] Radford A, Kim JW, Xu T, Brockman G, McLeavey C, Sutskever I. Robust speech recognition via large-scale weak supervision. In: Proceedings of the 40th International Conference on Machine Learning. Proc Mach Learn Res. 2023;202:28492–28518.

[14] Koenecke A, Choi ASG, Mei KX, Schellmann H, Sloane M. Careless Whisper: speech-to-text hallucination harms. In: Proceedings of the 2024 ACM Conference on Fairness, Accountability, and Transparency. New York: ACM; 2024. p. 1672–1681. doi:10.1145/3630106.3658996

[15] Kumar M, Kim SH, Lord C, Narayanan S. Improving speaker diarization for naturalistic child-adult conversational interactions using contextual information. J Acoust Soc Am. 2020;147(2):EL196–EL200. doi:10.1121/10.0000736

[16] Lahiri R, Feng T, Hebbar R, Lord C, Kim SH, Narayanan S. Robust self supervised speech embeddings for child-adult classification in interactions involving children with autism. In: Proc Interspeech 2023. 2023. p. 3557–3561. doi:10.21437/Interspeech.2023-1447

[17] MacWhinney B. The CHILDES project: tools for analyzing talk. 3rd ed. Mahwah, NJ: Lawrence Erlbaum Associates; 2000.

[18] Plaquet A, Bredin H. Powerset multi-class cross entropy loss for neural speaker diarization. In: Proc Interspeech 2023. 2023. p. 3222–3226. doi:10.21437/Interspeech.2023-205

[19] Geirhos R, Jacobsen JH, Michaelis C, Zemel R, Brendel W, Bethge M, et al. Shortcut learning in deep neural networks. Nat Mach Intell. 2020;2(11):665–673. doi:10.1038/s42256-020-00257-z

[20] Zhang J, Zhang Z, Wang Y, Yan Z, Song Q, Huang Y, et al. speechocean762: an open-source non-native English speech corpus for pronunciation assessment. In: Proc Interspeech 2021. 2021. p. 3710–3714. doi:10.21437/Interspeech.2021-1259

[21] Panayotov V, Chen G, Povey D, Khudanpur S. Librispeech: an ASR corpus based on public domain audio books. In: Proc IEEE Int Conf Acoust Speech Signal Process (ICASSP). 2015. p. 5206–5210. doi:10.1109/ICASSP.2015.7178964

[22] Witt SM, Young SJ. Phone-level pronunciation scoring and assessment for interactive language learning. Speech Commun. 2000;30(2–3):95–108. doi:10.1016/S0167-6393(99)00044-8

[23] Shriberg LD, Kwiatkowski J. Phonological disorders III: a procedure for assessing severity of involvement. J Speech Hear Disord. 1982;47(3):256–270. doi:10.1044/jshd.4703.256

[24] hexgrad. Kokoro-82M, version 1.0 [text-to-speech model]. Hugging Face; 2025. doi:10.57967/hf/4329

[25] Durette PN. gTTS: Google Text-to-Speech Python library [software]. Python Package Index. https://pypi.org/project/gTTS/

[26] DrivenData. pasketti-phonetic: a speech recognition model for children [model]. Hugging Face; 2026. https://huggingface.co/drivendata/pasketti-phonetic

[27] Chen S, Wang C, Chen Z, Wu Y, Liu S, Chen Z, et al. WavLM: large-scale self-supervised pre-training for full stack speech processing. IEEE J Sel Top Signal Process. 2022;16(6):1505–1518. doi:10.1109/JSTSP.2022.3188113

[28] Hu EJ, Shen Y, Wallis P, Allen-Zhu Z, Li Y, Wang S, et al. LoRA: low-rank adaptation of large language models. In: International Conference on Learning Representations; 2022. 2106.09685

[29] Microsoft Corporation. ONNX Runtime [software]. https://onnxruntime.ai

[30] OpenNMT. CTranslate2: fast inference engine for Transformer models [software]. https://github.com/OpenNMT/CTranslate2

[31] Sekoyan M, Koluguri NR, Tadevosyan N, Zelasko P, Bartley T, Karpov N, et al. Canary-1B-v2 & Parakeet-TDT-0.6B-v3: efficient and high-performance models for multilingual ASR and AST. 2509.14128 [Preprint]. 2025.

[32] Chu Y, Xu J, Yang Q, Wei H, Wei X, Guo Z, et al. Qwen2-Audio technical report. 2407.10759 [Preprint]. 2024.

[33] Wang H, Liang C, Wang S, Chen Z, Zhang B, Xiang X, et al. Wespeaker: a research and production oriented speaker embedding learning toolkit. In: Proc IEEE Int Conf Acoust Speech Signal Process (ICASSP). 2023. p. 1–5. doi:10.1109/ICASSP49357.2023.10096626

[34] Desplanques B, Thienpondt J, Demuynck K. ECAPA-TDNN: emphasized channel attention, propagation and aggregation in TDNN based speaker verification. In: Proc Interspeech 2020. 2020. p. 3830–3834. doi:10.21437/Interspeech.2020-2650

