## Supplementary Material for "Speech recognition models standardize developmental grammatical forms: a benchmark and a CPU-only model for child language sample analysis"

[1]ConductScience, Inc., Skokie, Illinois, USA
[*]Corresponding author: shuhan@conductscience.com


#### Contents

Tracks, measures, systems and abbreviations are as defined in the main text.

| Item | Purpose | Main-text callout |
| --- | --- | --- |
| Supplementary Figure S1 | Developmental forms retained against word accuracy on hard real child speech, including the recognizer trained without the KL penalty; out-of-dictionary forms retained with each speech synthesizer | Results: Phenome’s recognizer and reconciler each added developmental forms; Word accuracy and phone-level scoring; Ablations |
| Supplementary Table S1 | Speaker attribution for each mixture type, MLU error, and overlap detection with AUROC, for every speaker system | Results: A shared recording channel lowered the accuracy of speaker-embedding systems |
| Supplementary Table S2 | Both single-factor ablations on every track each was evaluated on | Results: Ablations |

### Supplementary Figures

Supplementary Figure S1 shows two comparisons from Tracks 2 and 2B for every recognizer. Panel a sets each recognizer's retention of developmental forms in clean synthesized speech against its word accuracy on the 40 hard real child utterances, and includes the recognizer trained without the KL penalty (main text, Ablations). Panel b shows, for each speech synthesizer, how many of the 40 out-of-dictionary forms each recognizer kept; no reconciler rule or training sentence names these forms.

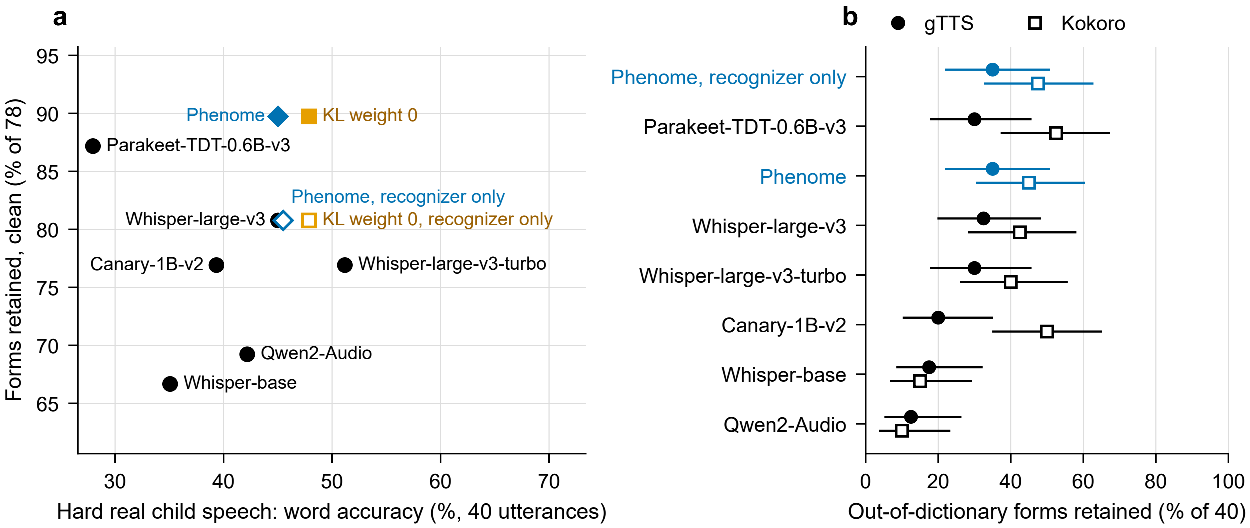


**Supplementary Figure S1:** Developmental forms against accuracy on hard real child speech, and retention of out-of-dictionary forms. (a) Word accuracy on 40 hard real child utterances against retention of 78 scored forms in clean speech, one point per recognizer. Blue diamonds, Phenome; orange squares, the recognizer trained with KL weight 0 (ablation); black circles, comparison recognizers. Open markers show a recognizer without the reconciler, and filled blue and orange markers the recognizer with it. (b) Retention of 40 out-of-dictionary forms synthesized with gTTS (filled circles) and with the Kokoro voice `af_aoede` (open squares); lines are Wilson 95% confidence intervals.

### Supplementary Tables

Supplementary Table S1 lists every speaker system on Tracks 3, 3B and 4A: attribution accuracy for each mixture type with unmatched channels, the median MLU error, overall accuracy with a matched channel, and overlap detection with its AUROC.

**Supplementary Table S1:** Child–adult speaker attribution, with unmatched and matched recording channels, and overlap detection. Attribution accuracy is the percentage of words assigned to the correct speaker, averaged over the child and the adult, in 40 child + woman and 40 child + man mixtures. MLU error is the median absolute difference, in morphemes, between the child's mean length of utterance computed from the system's attribution and from the reference, averaged over the two mixture types. Matched channel: the same mixtures after one 300–3,400 Hz band-pass filter and one room response (reverberation time 180 ms) were applied to both speakers. Overlap detection is scored on 20-ms frames in 80 simulated dialogues with overlapping turns. Dashes: WeSpeaker and ECAPA-TDNN assign one speaker per segment and cannot mark overlap; the question-mark rule produces no frame scores; the energy envelope does not attribute speakers. AUROC, area under the receiver operating characteristic curve.

| | Unmatched channel | | | | Matched channel | Overlap | |
|---|---|---|---|---|---|---|---|
| System | Child + woman (%) | Child + man (%) | Overall (%) | MLU error | Overall (%) | F1 | AUROC |
| Phenome speaker head | 99.6 | 100.0 | 99.8 | 0.00 | 99.0 | 0.82 | 0.996 |
| WeSpeaker ResNet34-LM | 100.0 | 100.0 | 100.0 | 0.00 | 95.0 | – | – |
| ECAPA-TDNN | 80.0 | 100.0 | 90.0 | 0.00 | 61.2 | – | – |
| Question-mark rule | 61.9 | 61.6 | 61.8 | 8.04 | 61.8 | – | – |
| Energy envelope | – | – | – | – | – | 0.17 | 0.808 |

Supplementary Table S2 lists the two single-factor ablations (main text, Ablations): the recognizer trained without the KL penalty on Tracks 1, 2 and 2B, and the speaker head trained without channel augmentation on Tracks 3, 3B and 4A.

**Supplementary Table S2:** Single-factor ablations. (a) Recognizer trained with the KL penalty to the base model removed (weight 0), all other settings unchanged; the reconciler runs on the final recipe's acoustic model in both rows that use it. Columns as in Table 2 of the main text: child WER (%), developmental forms retained of 78 (clean; pitch-shifted with noise), out-of-dictionary forms retained of 40 (gTTS; Kokoro), and word accuracy (%) and exact utterances (of 40) on hard real child speech. (b) Speaker head trained without channel augmentation, all other settings unchanged: words attributed correctly (%) with unmatched and matched channels, and overlap-detection F1.

| | | Forms (/78) | | Out-of-dict. (/40) | | Hard real child | |
|---|---|---|---|---|---|---|---|
| (a) Recognizer | Child WER | Clean | Shifted + noise | gTTS | Kokoro | Word acc. (%) | Exact (/40) |
| Base model (Whisper-large-v3-turbo) | 13.97 | 60 | 37 | 12 | 16 | 51.2 | 3 |
| Final recipe, recognizer only | 16.91 | 63 | 38 | 14 | 19 | 45.5 | 3 |
| KL weight 0, recognizer only | 14.16 | 63 | 36 | 12 | 17 | 47.9 | 4 |
| Final recipe + reconciler | 17.22 | 70 | 38 | 14 | 18 | 45.0 | 3 |
| KL weight 0 + reconciler | 14.35 | 70 | 36 | 12 | 16 | 47.9 | 4 |

| | Unmatched | Matched channel | | | |
|---|---|---|---|---|---|
| (b) Speaker head | Overall | Child + woman | Child + man | Overall | Overlap F1 |
| Final recipe (channel augmentation) | 99.8 | 98.1 | 100.0 | 99.0 | 0.82 |
| No channel augmentation | 99.8 | 94.3 | 99.0 | 96.6 | 0.84 |
